# Transcranial photobiomodulation for HIV-associated neurocognitive disorder: Protocol for a randomized, double-blind, sham-controlled clinical trial

**DOI:** 10.64898/2026.12.17.26370813

**Authors:** Dennison Carreiro Monteiro, Penelopy Rodrigues de Macêdo Farias, Thiago Bomfim Moreira, Paulo Brito da Silva Júnior, Idele de Melo Guimarães Cantalice, Vinicius Vianney Feitosa Pereira, Maria Luiza Vasconcelos Montenegro, Emilly Karoline de Santana Oliveira, Vitor Lins, Emmanuela Coeli A. da Silva, Patrícia Muniz F. de Moura

## Abstract

**Background:** HIV-associated neurocognitive disorder (HAND) persists among people living with HIV (PLWH) despite effective antiretroviral therapy (ART), and no specific treatment is available. Chronic neuroinflammation, mitochondrial dysfunction, and synaptic injury are thought to underlie the disorder. Transcranial photobiomodulation (tPBM) with near-infrared light has been proposed to modulate cellular bioenergetics, inflammatory signaling, and neuroplasticity, but it has not been tested in this population.

**Methods:** This pilot, proof-of-concept, randomized, double-blind, sham-controlled, parallel-group trial will enroll 60 adults receiving ART for at least six months who report cognitive complaints and score ≤19 on the Montreal Cognitive Assessment, a screening and eligibility criterion. Participants will be randomized 1:1 to active helmet-based tPBM or sham stimulation, delivered in 18 sessions of 25 minutes over six weeks (256 light-emitting diodes; 810 nm; pulsed at 40 Hz with a 75% duty cycle; estimated average irradiance 40.4 mW/cm² and radiant exposure 60.6 J/cm² per session). Assessments will occur at baseline, immediately after treatment, and 90 days after the last session. The primary outcome is the change in global cognitive performance on a neuropsychological battery from baseline to post-treatment. Secondary outcomes include cognitive domain scores, quality of life, daytime sleepiness, inflammatory and neurotrophic blood biomarkers (interleukin-6, tumor necrosis factor-α, brain-derived neurotrophic factor, and high-sensitivity C-reactive protein), maintenance of effects at follow-up, and adverse events. APOE, BDNF, and COMT polymorphisms will be examined as exploratory moderators of response. Primary analyses will follow the intention-to-treat principle using mixed-effects models, with emphasis on effect estimates and their precision.

**Discussion:** This pilot trial will provide controlled estimates of the cognitive effects of tPBM in PLWH with cognitive impairment, their persistence after treatment, and their biological correlates, informing the design of confirmatory trials.

**Trial registration:** Brazilian Registry of Clinical Trials (ReBEC), RBR-5wm9m42 (https://ensaiosclinicos.gov.br/rg/RBR-5wm9m42).

## Introduction

Combination antiretroviral therapy (ART) has transformed HIV infection into a chronic condition, but cognitive impairment persists in a substantial proportion of people living with HIV (PLWH) [1,2]. HIV-associated neurocognitive disorder (HAND), as defined by the Frascati criteria, encompasses asymptomatic neurocognitive impairment, mild neurocognitive disorder, and HIV-associated dementia [3]. In the ART era, dementia has become uncommon and milder forms predominate, typically involving attention, executive function, processing and psychomotor speed, and memory, often accompanied by apathy and depressive symptoms [4–6]. A global meta-analysis estimated the pooled prevalence of HAND at approximately 43%, with most cases classified as asymptomatic [7]. Estimates nevertheless vary widely across studies, reflecting differences in population characteristics, comorbidities, normative data, and diagnostic procedures. Because the Frascati criteria may overestimate impairment, particularly in its asymptomatic form, revised approaches to classification have been proposed [8]. Even mild impairment, however, can compromise treatment adherence, employment, and independence in instrumental activities of daily living [1,9].

The pathophysiology of HAND is multifactorial. HIV enters the central nervous system early in infection, and infected or activated perivascular macrophages and microglia, together with reactive astrocytes, sustain low-grade neuroinflammation that persists despite systemic viral suppression [10,11]. Viral proteins such as Tat and gp120 and proinflammatory cytokines such as interleukin-6 (IL-6) and tumor necrosis factor-α (TNF-α) promote oxidative stress and excitotoxicity, leading predominantly to synaptodendritic injury rather than widespread neuronal loss [6,9]. Mitochondrial dysfunction is a convergent pathway: viral proteins and some antiretroviral drugs impair mitochondrial respiration and dynamics, reducing the energy available for synaptic function and increasing the production of reactive oxygen species [12]. Reduced neurotrophic support may further limit synaptic maintenance and plasticity [9]. The relative contribution of these mechanisms likely differs between individuals, which may partly explain the clinical heterogeneity of HAND.

No pharmacological treatment has been approved specifically for HAND. Management relies on sustained viral suppression and control of comorbidities, and neither central nervous system–targeted antiretroviral regimens nor adjunctive agents tested to date have produced consistent cognitive benefits [6,9]. Non-pharmacological approaches, including cognitive training and transcranial direct current stimulation, have been explored in small trials [13], but the evidence remains preliminary. Interventions that act on downstream mechanisms of injury without adding to the pharmacological burden of ART therefore warrant investigation.

Photobiomodulation (PBM) consists of the application of red or near-infrared (NIR) light at low irradiance to modulate cellular function without causing thermal damage. The most extensively studied mechanism is the absorption of photons by cytochrome c oxidase, complex IV of the mitochondrial respiratory chain, possibly through the photodissociation of inhibitory nitric oxide, leading to increased electron transport, mitochondrial membrane potential, and adenosine triphosphate (ATP) production [14]. Other photoacceptors, including light- and heat-gated ion channels, have also been proposed, and the relative contribution of each pathway in human brain tissue remains uncertain [15]. Secondary signaling through reactive oxygen species, nitric oxide, and calcium may activate transcription factors related to cell survival, antioxidant defense, and anti-inflammatory responses [14,16]. These are mechanistic hypotheses derived largely from cellular and animal studies. In animal models, transcranial photobiomodulation (tPBM) has been associated with reduced microglial activation and proinflammatory cytokine levels, increased cerebral blood flow, higher brain-derived neurotrophic factor (BDNF) expression, and enhanced synaptogenesis and neurogenesis [16,17]. Whether these effects occur in humans to a comparable extent has not been established. NIR light is strongly attenuated by the scalp and skull, and only a small and variable fraction of the incident light is estimated to reach the cortex [18].

Clinical evidence on tPBM and cognition in humans is more limited. A meta-analysis of small sham-controlled studies in healthy young adults suggested improvements in attention and memory, while noting heterogeneity and methodological limitations [19]. Small trials and case series in traumatic brain injury, dementia, and major depressive disorder have reported cognitive or clinical improvement, but samples were small, stimulation parameters varied considerably, and many studies lacked a sham control [20,21]. These findings cannot be directly extrapolated to HAND, which differs from these conditions in etiology, age profile, and inflammatory milieu. The rationale for testing tPBM in HAND rests on the correspondence between the processes thought to sustain cognitive impairment in PLWH and those that tPBM is proposed to modulate. Mitochondrial dysfunction and impaired energy metabolism could be addressed by the effects of NIR light on mitochondrial respiration; persistent glial activation by the anti-inflammatory effects reported in preclinical models; and synaptodendritic injury, the pathological change most closely associated with cognitive deficits in HAND, by effects on neurotrophic signaling and synaptic plasticity. Because these processes operate downstream of viral replication, tPBM would complement rather than replace ART. In a literature search conducted before submission, we did not identify any published randomized controlled trial of tPBM in PLWH with cognitive impairment. It is therefore unknown whether tPBM improves cognition in this population, whether any effect persists after treatment, and whether cognitive changes are accompanied by changes in peripheral inflammatory and neurotrophic markers. Response is also likely to vary between individuals, and common polymorphisms in genes related to neurotrophic signaling (BDNF), prefrontal dopaminergic transmission (COMT), and vulnerability to neurodegeneration (APOE) are plausible sources of this variability.

### Objectives and hypotheses

The primary objective of this pilot trial is to estimate the effect of helmet-based tPBM, compared with sham stimulation, on global cognitive performance in PLWH with cognitive impairment.

Secondary objectives are to examine effects on specific cognitive domains, quality of life, and daytime sleepiness; changes in IL-6, TNF-α, high-sensitivity C-reactive protein (hs-CRP), and BDNF; the maintenance of cognitive effects 90 days after treatment; and safety and tolerability. An exploratory objective is to examine whether APOE, BDNF, and COMT polymorphisms are associated with treatment response.

We hypothesize that, compared with sham stimulation, active tPBM will be associated with greater improvement in global cognitive performance after the intervention (primary hypothesis), with improvements in specific domains, particularly executive function and processing speed, the domains most often affected in HAND [1]. We further hypothesize that active tPBM will be associated with reductions in circulating inflammatory markers, particularly IL-6 and TNF-α, with increases in peripheral BDNF levels, and with improvements in quality of life and daytime sleepiness, with a tolerability profile similar to that of sham. Finally, we hypothesize that cognitive gains observed after treatment will be at least partly maintained at the 90-day follow-up. Given the pilot design, these hypotheses will be examined through effect estimates and their precision rather than through confirmatory tests of efficacy.

## Materials and methods

This protocol is reported in accordance with the SPIRIT 2025 statement [22] (S1 Checklist); the schedule of enrollment, interventions, and assessments is shown in Fig 1. The results of the trial will be reported according to CONSORT 2025 [23].

**Fig 1.**
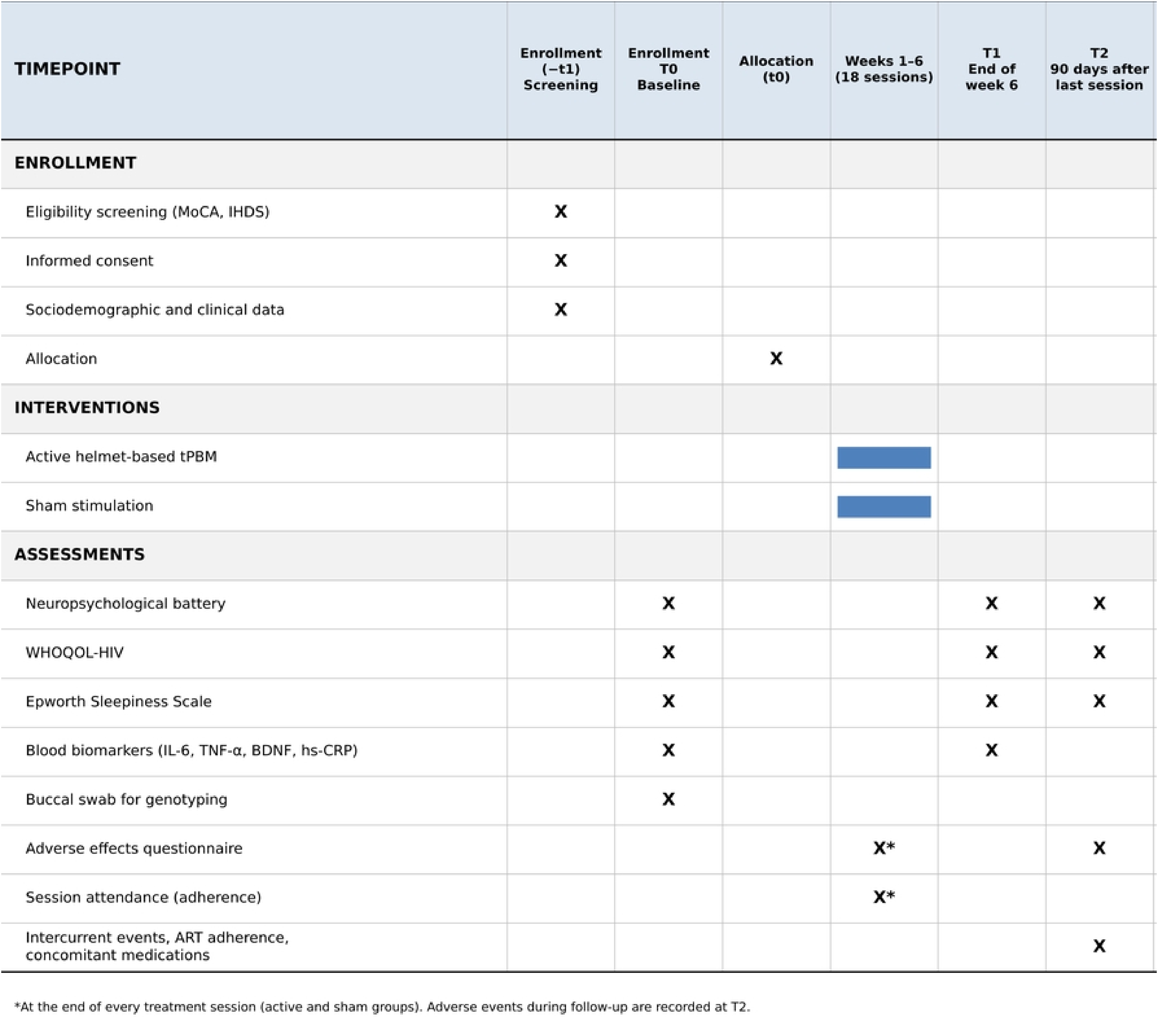
Schedule of enrollment, interventions, and assessments (SPIRIT figure). T0, baseline (before randomization); T1, immediately after the six-week intervention; T2, 90 days after the final session. tPBM, transcranial photobiomodulation; MoCA, Montreal Cognitive Assessment; IHDS, International HIV Dementia Scale; WHOQOL-HIV, World Health Organization Quality of Life instrument for HIV; IL-6, interleukin-6; TNF-α, tumor necrosis factor-α; BDNF, brain-derived neurotrophic factor; hs-CRP, high-sensitivity C-reactive protein.

### Study design and setting

This is a pilot, proof-of-concept, randomized, double-blind, sham-controlled clinical trial with two parallel groups and a 1:1 allocation ratio, designed to estimate the effects of active tPBM relative to sham stimulation. A sham comparator was chosen to control for expectation, observation, and other nonspecific effects of the treatment setting, which are particularly relevant when outcomes depend on cognitive performance and self-report. Participants will be recruited from the Infectious and Parasitic Diseases outpatient clinic of Oswaldo Cruz University Hospital, a tertiary referral center for PLWH within the Brazilian Unified Health System (SUS) in Recife, Brazil. All treatment sessions and clinical, cognitive, and laboratory assessments will take place at the Monteiro Institute of Neuromodulation (IMONN), an outpatient facility equipped for non-invasive neuromodulation protocols, under the direct supervision of the research team. Data collection is expected to last approximately 18 months.

The trial sponsor is Head Up S.A. (Rua Paraná, 182, Sala 23, Vila Mathias, Santos, SP, 11075-320, Brazil). The Faculty of Medical Sciences, University of Pernambuco, is the proposing institution of the approved protocol. Head Up S.A. provides the tPBM devices and funds participants’ transport expenses and the purchase of laboratory reagents and test materials. The funder has no role in study design, data collection, data management, statistical analysis, interpretation of results, manuscript preparation, or the decision to submit for publication, and has no authority over these activities. There is no separate steering committee; the trial is coordinated by the principal investigators, who are responsible for its day-to-day conduct.

### Patient and public involvement

Patients and members of the public were not involved in the design of this trial and are not involved in its conduct or in the planning of its reporting.

### Participants and eligibility criteria

Eligible participants will be adults (≥18 years) with HIV infection confirmed according to current clinical and laboratory criteria who have been receiving ART regularly for at least six months, report subjective cognitive decline (described by the participant or observed by family members), and present cognitive impairment compatible with HAND, operationalized for eligibility purposes as a Montreal Cognitive Assessment (MoCA) score ≤19. The MoCA is used as a screening and eligibility instrument and does not by itself establish a diagnosis of HAND; cognitive status will be further characterized with the International HIV Dementia Scale (IHDS) and the neuropsychological battery described below.

Exclusion criteria are neurological or psychiatric disorders that may account for the cognitive impairment (e.g., stroke, traumatic brain injury, bipolar disorder, or schizophrenia); active central nervous system infection; alcohol or other substance misuse within the previous six months; contraindications to photobiomodulation, including a history of photosensitivity, use of photosensitizing medications, or active implanted cranial electronic devices; sensory deficits severe enough to interfere with neuropsychological testing; pregnancy; and any condition that, in the investigators’ judgment, would compromise study participation.

Treatment sessions will be delivered by a nurse trained in the study procedures by the principal investigator (D.C.M.), and cognitive assessments will be performed by a trained neuropsychologist.

### Recruitment

Recruitment will be conducted in partnership with the multiprofessional team of the outpatient clinic. Potentially eligible patients will be identified during routine care and approached by a psychiatrist from the research team, who will invite them to undergo clinical and neuropsychological screening for eligibility. Sociodemographic and clinical data, including the antiretroviral regimen and laboratory results, will be obtained by interview and from medical records with the participant’s consent. An average enrollment of approximately five participants per month is expected, which would complete recruitment within 12 months.

### Sample size justification

Because this is a pilot, proof-of-concept trial, no formal sample size calculation based on statistical power was performed. The trial is not designed to provide a definitive test of efficacy; its purpose is to generate preliminary estimates of the magnitude of between-group differences, of the variability of the cognitive outcomes, and of the rates of adherence and attrition, which will inform the sample size calculation of a subsequent confirmatory trial. Methodological work on pilot randomized trials indicates that sample size should be justified by the precision with which such parameters, particularly the standard deviation of a continuous outcome, can be estimated rather than by power [24,25]. A total of 60 participants (30 per group) was planned, based on the expected recruitment capacity of the outpatient clinic and the resources available during the study period, and comparable to the sample sizes of previous clinical studies of tPBM [20,21].

### Randomization and allocation concealment

Participants will be randomly assigned in a 1:1 ratio to either active or sham tPBM using a computer-generated block randomization sequence with a fixed block size of 20, generated with the Research Randomizer website (www.randomizer.org). Randomization will not be stratified. The sequence will be generated by one investigator (E.K.S.O.), who will keep it in an encrypted file and will not be involved in recruitment, treatment delivery, or clinical or cognitive assessments. Participants will be randomized after completing the baseline assessment (T0); the allocation will then be communicated by this investigator to the nurse who delivers the sessions. The psychiatrist who enrolls participants and the neuropsychologist will not have access to the allocation sequence.

### Blinding

Participants and outcome assessors, including the neuropsychologist, will be blinded to treatment allocation. The nurse who delivers the sessions configures the device and therefore will not be blinded; she will not take part in outcome assessment and will be instructed not to disclose allocation to participants or assessors. Laboratory personnel performing the biomarker and genetic analyses and the statistician will also be blinded to allocation. Emergency unblinding will be permitted only in the event of a serious adverse event, at the request of the responsible physician, and will be performed by the investigator who holds the allocation sequence. The integrity of blinding will not be formally assessed.

### Interventions

#### Active helmet-based tPBM

Participants allocated to active treatment will receive helmet-based transcranial photobiomodulation (tPBM) with a multi-LED device (Head Up®, Brazil). The helmet is the same model used in our previous open-label study of tPBM in treatment-resistant depression (PHOTORED), in which its 256 LEDs (50 mW each) delivered a total optical output of 12.8 W [26]; in the present trial, the helmet is fitted with 60 mW LEDs. The device has 256 NIR light-emitting diodes (LEDs) distributed over the inner surface of the helmet (S1 Fig). Each LED emits at 810 nm with a nominal optical output of 60 mW, for a total nominal optical power of 15.36 W. Stimulation will be delivered in pulsed mode at 40 Hz with a 75% duty cycle, corresponding to pulses of 18.75 ms separated by 6.25 ms, assuming regular rectangular pulses. Assuming that the 60 mW output corresponds to the optical power during the on-phase of each pulse, the average optical power is 11.52 W. With an estimated illuminated scalp area of 285 cm², the estimated average irradiance at the scalp is 40.4 mW/cm², and each 25-minute (1,500 s) session corresponds to an estimated radiant exposure of 60.6 J/cm² and an estimated radiant energy of 17,280 J. Over 18 sessions, the estimated cumulative radiant exposure is approximately 1,091 J/cm² and the cumulative radiant energy is 311,040 J (Table 1).

**Table 1.** Technical and dosimetric parameters of the helmet-based transcranial photobiomodulation (tPBM) protocol.

| **Parameter** | **Value** |
|---|---|
| Device | Head Up® (Brazil) |
| Light source | Near-infrared light-emitting diodes (LEDs) |
| Number of LEDs | 256 |
| Wavelength | 810 nm |
| Optical output per LED (nominal) | 60 mW |
| Total nominal optical power | 15.36 W |
| Emission mode | Pulsed |
| Pulse frequency | 40 Hz |
| Duty cycle | 75% |
| Pulse duration / off-time<sup>a</sup> | 18.75 ms / 6.25 ms |
| Average optical power<sup>b</sup> | 11.52 W |
| Estimated illuminated scalp area | 285 cm<sup>2</sup> |
| Estimated average irradiance<sup>b</sup> | 40.4 mW/cm<sup>2</sup> |
| Session duration | 25 min (1,500 s) |
| Estimated radiant exposure per session<sup>b</sup> | 60.6 J/cm<sup>2</sup> |
| Estimated radiant energy per session<sup>b</sup> | 17,280 J |
| Treatment frequency and duration | Three sessions per week for six consecutive weeks |
| Total number of sessions | 18 |
| Estimated cumulative radiant exposure<sup>b</sup> | ≈1,091 J/cm<sup>2</sup> |
| Estimated cumulative radiant energy<sup>b</sup> | 311,040 J |

<sup>a</sup> Assuming regular rectangular pulses (period 25 ms). <sup>b</sup> Calculated values assuming that the 60 mW output per LED corresponds to the optical power during the on-phase of each pulse: average optical power = total nominal power × duty cycle; irradiance = average optical power ÷ illuminated area; radiant exposure = irradiance × session duration; radiant energy = average optical power × session duration. Values refer to light emitted at the scalp surface, are not direct measurements, and do not represent the energy absorbed by brain tissue.

These values are calculated estimates of the light emitted by the device at the scalp surface, not direct measurements. Because NIR light is absorbed and scattered by the scalp, skull, and cerebrospinal fluid [18], only a fraction reaches the cortex, and the irradiance reaching different brain regions is not expected to be uniform. The energy absorbed by brain tissue therefore cannot be inferred from these figures. Optical output is based on the manufacturer’s specification and calibration; device operation will be checked before each session. Scalp temperature will not be measured, but sensations of warmth will be recorded on the adverse effects questionnaire.

Sessions will be administered three times per week for six consecutive weeks, for a total of 18 sessions. During each session, participants will remain comfortably seated with their eyes closed and wearing opaque eye protection, and the helmet will be positioned to ensure contact with the scalp without excessive pressure. Before each application, the operator will check the device and confirm the absence of photosensitivity.

#### Sham stimulation

Participants allocated to sham stimulation will follow the same procedures as the active group, including helmet positioning, session duration, treatment frequency, and instructions. The device, identical in appearance and operation, will be set to a 0% duty cycle: it will remain switched on and display only its standby indicator light, without emitting therapeutic NIR light. Because the active device may emit a faint visible red glow during stimulation (S1 Fig), participants will keep their eyes closed and wear opaque eye protection throughout each session to limit visual cues. In both groups, the helmet and eye protection will be put in place before the device is switched on. Potential differences in warmth and light between active and sham sessions are discussed as a limitation.

#### Criteria for discontinuing or modifying interventions

Adverse effects rated as moderate or severe will be reviewed by the clinical team before the next session and may lead to postponement or temporary suspension of treatment at the physician’s discretion. Participants with serious adverse events will be referred for immediate medical evaluation. Participants may withdraw consent at any time without any effect on their care. The intervention will be permanently discontinued only in the event of a serious adverse event, withdrawal of consent, or a clinical decision by the responsible physician. Participants who discontinue the intervention, but do not withdraw consent, will continue to be invited to the T1 and T2 assessments.

#### Adherence and retention

All sessions will be supervised, and adherence will be recorded through attendance records. Participants will be reimbursed for transport and meal expenses related to study visits.

Participants will receive a reminder by WhatsApp message or telephone call on the day before each session and assessment visit, and the team will contact participants who miss a session to reschedule.

#### Concomitant care

Participants will continue their usual ART and clinical care. Adherence to ART, concomitant medication use, and intercurrent clinical events will be recorded. Participants will be advised to keep psychotropic medications stable and to avoid starting other neuromodulation techniques or new cognitive rehabilitation during the study, whenever clinically possible. These treatments will not lead to exclusion; any such changes will be recorded and considered in the interpretation of the results.

### Assessment schedule

Assessments will take place at three time points: at baseline, before randomization (T0); immediately after the six-week intervention (T1); and 90 days after the final treatment session (T2) (Fig 1). The neuropsychological battery, the WHOQOL-HIV, and the Epworth Sleepiness Scale will be administered at all three time points. Blood samples for biomarker analyses will be collected at T0 and T1, buccal swabs for genotyping will be collected only at T0, and adverse effects will be recorded at every treatment session and during follow-up.

### Outcomes

The primary outcome is the change in global cognitive performance from T0 to T1, assessed with the neuropsychological battery (Digit Span, Stroop Color and Word Test, Trail Making Test Parts A and B, Coding, story recall, and semantic and phonemic verbal fluency) and summarized as the mean of the composite scores of the cognitive domains (attention and working memory, executive function, processing speed, episodic memory, and verbal fluency). Raw scores will be converted into z-scores using the mean and standard deviation of the whole sample at T0. Scores for timed tests (Trail Making Test Parts A and B and Stroop time) will be inverted so that higher values indicate better performance. Each domain score will be the mean of the z-scores of its tests, and the global score will be the mean of the five domain scores, calculated when at least four domains are available; a domain will be considered available when at least one of its tests is complete.

Secondary outcomes are (i) changes in each cognitive domain, including the proportion of participants with reliable individual improvement; (ii) changes in quality of life, assessed with the WHOQOL-HIV at T0, T1, and T2; (iii) changes in daytime sleepiness, assessed with the Epworth Sleepiness Scale at T0, T1, and T2; (iv) changes in IL-6, TNF-α, BDNF, and hs-CRP from T0 to T1; (v) the maintenance of cognitive effects, assessed by comparing battery results at T1 and T2; and (vi) safety and tolerability, assessed through the systematic recording of adverse events during the intervention and follow-up periods. Associations between APOE, BDNF, and COMT genotypes and treatment response will be examined as exploratory analyses.

### Neuropsychological assessment

All cognitive assessments will be performed by a trained neuropsychologist blinded to group allocation. Cognitive screening will use the validated Brazilian version of the MoCA [27,28], a brief instrument sensitive to mild cognitive impairment, and the IHDS [29], which was developed to detect HIV-related cognitive impairment through timed motor and psychomotor tasks and a memory recall item and is suitable for individuals with low educational attainment. Participants who meet the screening criteria will then complete a neuropsychological battery targeting the domains most frequently affected in HAND, in which deficits in processing speed, attention, executive function, and memory predominate [1,6] (Table 2).

**Table 2.**
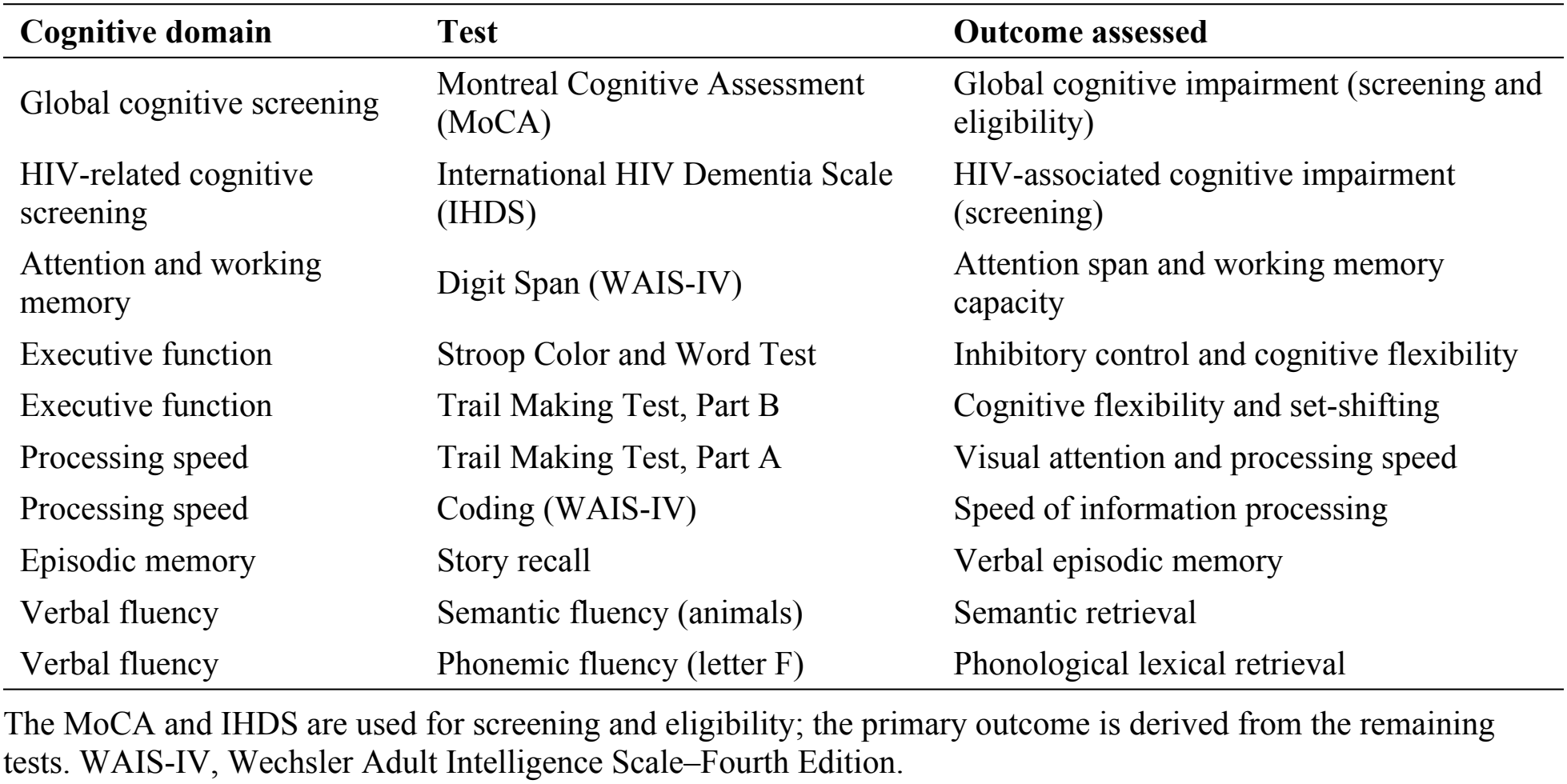
Cognitive screening instruments and neuropsychological battery by cognitive domain.

Attention and working memory will be assessed with the Digit Span subtest of the Wechsler Adult Intelligence Scale–Fourth Edition (WAIS-IV) [30]. Executive function will be assessed with the Stroop Color and Word Test [31] and the Trail Making Test Part B [32], and processing speed with the Trail Making Test Part A and the WAIS-IV Coding subtest. Episodic memory will be assessed with a story recall task, and verbal fluency with semantic (animals) and phonemic (letter F) fluency tasks [33]. Reliable change indices will be calculated to classify clinically meaningful change at the individual level [34]. Published Brazilian versions and normative data will be used, and alternate forms will be used at follow-up assessments where available. Because the battery will be repeated three times, reliable change indices will be corrected for practice effects estimated in the sham group.

### Clinical scales and safety monitoring

Quality of life will be assessed with the Brazilian version of the WHOQOL-HIV [35] and daytime sleepiness with the Epworth Sleepiness Scale [36], both at T0, T1, and T2. The abbreviated version (WHOQOL-HIV-BREF) will be used, together with the Brazilian Portuguese version of the Epworth Sleepiness Scale [37]. At T2, adverse events during follow-up, intercurrent clinical events, adherence to ART, and concomitant medication use will also be recorded.

Harms will be assessed at every session through direct observation and a standardized adverse effects questionnaire developed for this study, administered at the end of each session in both groups. The questionnaire covers local heat or irritation, scalp discomfort, headache, fatigue, irritability, and insomnia, with space for other symptoms, and rates the intensity of each on a five-point ordinal scale (absent, mild, moderate, severe, very severe). Moderate or severe events will be reviewed by the clinical team before the next session, and serious adverse events will be reported to the Research Ethics Committee.

### Biomarker assessment

Peripheral blood will be collected to quantify plasma IL-6, TNF-α, hs-CRP, and BDNF. These markers were selected to index processes implicated in HAND that tPBM is proposed to modulate (Fig 2). IL-6 and TNF-α are proinflammatory cytokines produced by activated monocytes, macrophages, and glial cells, and persistent immune activation despite viral suppression has been associated with cognitive impairment in PLWH [9,10]. hs-CRP is an acute-phase protein that reflects systemic inflammation. BDNF supports synaptic plasticity and neuronal survival. Because PBM has been associated with reduced proinflammatory cytokine levels and increased BDNF expression in preclinical models [16,17], these markers may provide exploratory information on the biological changes that accompany any cognitive effect.

**Fig 2.**
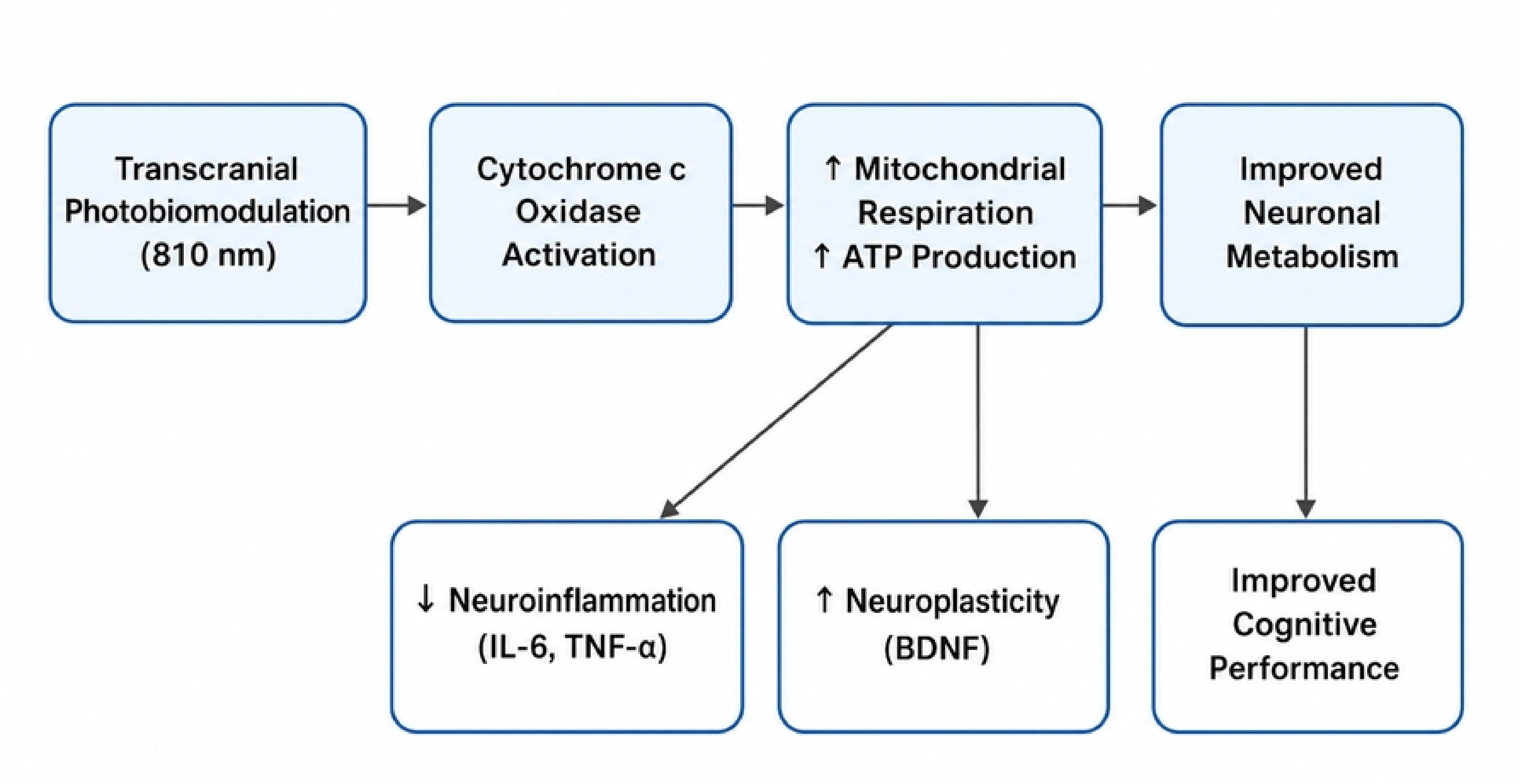
Proposed biological pathways through which transcranial photobiomodulation (tPBM) may influence cognitive performance. Absorption of near-infrared light (810 nm) by cytochrome c oxidase is hypothesized to enhance mitochondrial respiration and ATP production. Downstream effects, described mainly in preclinical studies, include attenuation of neuroinflammatory signaling (e.g., IL-6 and TNF-α) and increased neurotrophic support (e.g., BDNF). Arrows represent hypothesized relationships rather than causal pathways established in humans; other photoacceptors, such as light- or heat-gated ion channels, have also been proposed. ATP, adenosine triphosphate; BDNF, brain-derived neurotrophic factor; IL-6, interleukin-6; TNF-α, tumor necrosis factor-α.

Circulating cytokines reflect systemic inflammation and are not direct measures of neuroinflammation within the central nervous system, and peripheral BDNF derives largely from non-neural sources, so changes in its circulating levels cannot be taken as direct evidence of altered cerebral neuroplasticity.

Peripheral venous blood (5 mL) will be collected into EDTA tubes following standardized pre-analytical procedures; fasting will not be required. Samples will be processed within two hours of collection, and plasma will be stored at −80 °C until analysis. Biomarkers will be quantified in duplicate by enzyme-linked immunosorbent assay (ELISA) with validated kits, according to the manufacturers’ specifications. Laboratory procedures will follow established quality-control standards, including equipment calibration and monitoring of assay reproducibility. Commercial kits validated for human samples will be used; the manufacturer, lot number, and analytical sensitivity of each kit will be recorded and reported with the results.

### Genetic analysis

Genetic analyses will explore whether common functional polymorphisms are associated with individual differences in response to tPBM. APOE ε4 carrier status will be determined from the single-nucleotide polymorphisms rs429358 and rs7412. APOE ε4 is the main genetic risk factor for late-onset Alzheimer’s disease and has been associated with cognitive impairment in PLWH in a meta-analysis, although findings across individual studies are inconsistent [38]. The BDNF Val66Met polymorphism (rs6265) affects activity-dependent BDNF secretion and has been related to memory performance and neuroplasticity, whereas the COMT Val158Met polymorphism (rs4680) influences dopamine catabolism in the prefrontal cortex and has been related to executive function. Both have been examined as candidate modifiers of cognitive performance in PLWH, with inconclusive results [39]. Given the sample size, these analyses are exploratory and intended to generate hypotheses rather than to identify predictors of individual response.

DNA will be extracted from buccal swab samples collected at T0 with commercial kits and stored at −20 °C until analysis. Genotyping will be performed by real-time polymerase chain reaction (qPCR) with allele-specific TaqMan® probes, in duplicate, and a subset of samples will be reanalyzed to verify consistency (Table 3).

**Table 3.** Biomarkers and genetic polymorphisms analyzed.

| **Category** | **Marker or gene** | **Method** | **Rationale** |
|---|---|---|---|
| Inflammatory marker | Interleukin-6 (IL-6) | ELISA | Proinflammatory cytokine; marker of systemic immune activation |
| Inflammatory marker | Tumor necrosis factor-α (TNF-α) | ELISA | Proinflammatory cytokine implicated in neuronal and synaptic injury |
| Inflammatory marker | High-sensitivity C-reactive protein (hs-CRP) | ELISA | Acute-phase protein reflecting systemic inflammation |
| Neurotrophic factor | Brain-derived neurotrophic factor (BDNF) | ELISA | Neurotrophin involved in synaptic plasticity; peripheral levels are an indirect marker |
| Genetic polymorphism | APOE ε4 (rs429358, rs7412) | qPCR | Risk allele for neurodegeneration; associated with cognitive impairment in PLWH |
| Genetic polymorphism | BDNF Val66Met (rs6265) | qPCR | Affects activity-dependent BDNF secretion; candidate moderator of response |
| Genetic polymorphism | COMT Val158Met (rs4680) | qPCR | Influences prefrontal dopamine catabolism and executive function |

Biomarkers will be measured in plasma (EDTA tubes) in duplicate at T0 and T1; genotyping will be performed once on buccal swab DNA collected at T0. ELISA, enzyme-linked immunosorbent assay; PLWH, people living with HIV; qPCR, real-time polymerase chain reaction.

### Data collection and management

Data will be recorded on standardized case report forms and entered into coded electronic spreadsheets stored on a password-protected computer with access restricted to the research team. Each participant will be identified only by an alphanumeric code. The database will be reviewed for consistency and completeness before analysis. Data will be retained for at least five years after study completion. Data will be double-entered, with range and consistency checks. E.K.S.O. will be responsible for data management, and the database will be stored on a password-protected server at IMONN with regular backups.

### Statistical analysis

Analyses will be performed with IBM SPSS Statistics, version 27. Demographic and clinical characteristics will be summarized as means and standard deviations, with 95% confidence intervals (CIs), for continuous variables and as frequencies and percentages for categorical variables. Distributional assumptions will be examined with the Kolmogorov–Smirnov and Shapiro–Wilk tests, as appropriate.

The primary analysis will follow the intention-to-treat principle, including all randomized participants; per-protocol analyses, restricted to participants who complete all 18 sessions and the T1 assessment, will be performed as a supplementary analysis (Fig 3). Intervention effects will be estimated with mixed-effects models including group (active tPBM vs. sham), time (T0, T1, and T2), and the group × time interaction as fixed factors; these models account for within-subject correlation and accommodate participants with incomplete observations [40,41]. The primary contrast will be the between-group difference in the change in global cognitive score from T0 to T1, reported with its 95% CI. Models will be adjusted for age and education. Models will include a random intercept for each participant and an unstructured covariance matrix for the repeated measurements; simpler structures will be used if the model does not converge.

**Fig 3.**
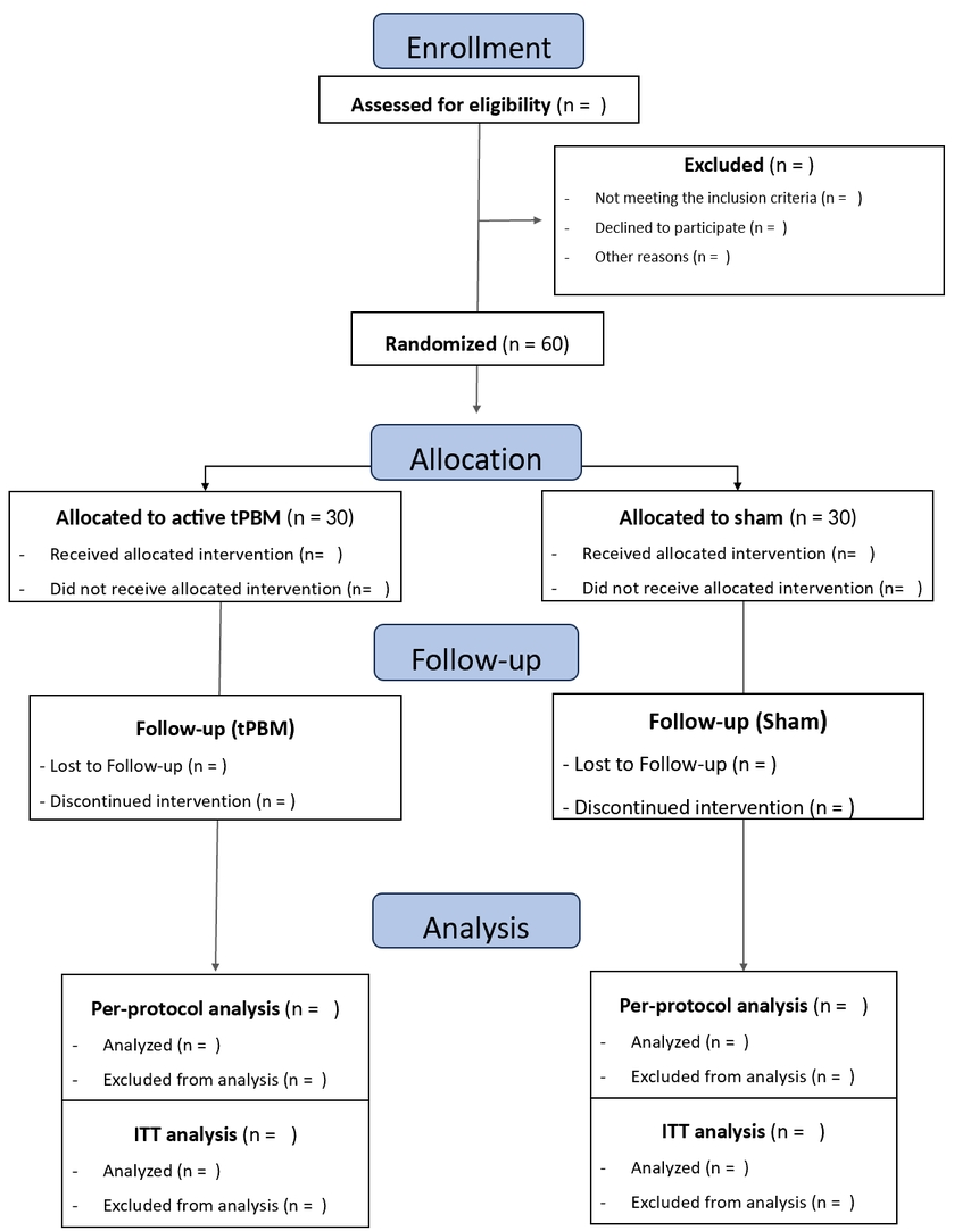
Planned participant flow diagram. Sixty participants will be randomized in a 1:1 ratio to active transcranial photobiomodulation (tPBM) or sham stimulation. The diagram shows the planned flow only; numbers will be completed when the trial results are reported. The intention-to-treat (ITT) analysis is the primary analysis; the per-protocol analysis is supplementary.

Significant main effects or interactions will be followed by post hoc comparisons with Bonferroni correction [42]. Secondary outcomes will be analyzed with the same approach, and the proportion of participants with reliable improvement will be compared between groups.

Associations between genetic polymorphisms and treatment response will be explored with multiple regression models [43]. All tests will be two-tailed, with statistical significance set at p < 0.05.

Missing outcome data will be handled by last observation carried forward, as specified in the approved protocol. Between-group effect sizes will be reported as Hedges’ g with 95% CIs. Because this is a pilot trial, results will be interpreted primarily through effect estimates and their precision, and statistical significance will not be taken as conclusive evidence of efficacy.

Biomarker and genetic analyses will be interpreted as exploratory. Because secondary outcomes are exploratory, no adjustment for multiplicity across secondary outcomes will be made. As sensitivity analyses, the primary analysis will be repeated using multiple imputation of missing data, and the per-protocol analysis described above will be compared with the intention-to-treat results.

### Monitoring

No independent data monitoring committee will be established, given the short duration of the trial and the low-risk, non-invasive nature of the intervention. Trial conduct and safety data, including adverse events, will be monitored internally by the investigators. The investigators will review adverse events, adherence, and recruitment monthly. No interim analyses, formal stopping rules, or external audits are planned.

### Ethical considerations

The protocol was approved by the Research Ethics Committee of the Complexo Hospitalar HUOC/PROCAPE, University of Pernambuco (approval number 8.328.504; CAAE 95087626.5.0000.5192; protocol version 2, approved on April 1, 2026). The study will be conducted in accordance with the Declaration of Helsinki, Resolution No. 466/2012 of the Brazilian National Health Council, and the Brazilian General Data Protection Law (Law No. 13,709/2018). Partial and final reports will be submitted to the Research Ethics Committee through Plataforma Brasil. Important protocol amendments will be submitted to the Research Ethics Committee for approval before implementation, updated in the trial registry, and reported in the publication of the trial results.

Written informed consent will be obtained before enrollment by members of the research team, after a detailed explanation of the study procedures, potential risks, and expected benefits. The consent form may be read aloud to the participant, is signed in two copies by the participant and the researcher, and includes signature fields for two witnesses not linked to the research team.

The consent form covers access to medical records and the collection of blood and buccal samples for biomarker and genetic analyses. Biological samples will be coded, will not be stored in a biobank, and will be discarded in accordance with biosafety regulations after the ELISA and genotyping analyses.

Participant confidentiality will be protected by coding all records with alphanumeric identifiers, restricting access to the research team, and presenting results only in aggregate form. tPBM is considered a non-invasive, low-risk intervention; expected adverse effects are mild and may include transient scalp discomfort, headache, or fatigue. Participants who experience relevant discomfort or distress during any procedure may be withdrawn from that activity and will be referred for appropriate care when necessary. The consent form guarantees compensation for proven damages resulting from participation. After completion of the trial, all participants will receive individual feedback on their cognitive assessments.

### Dissemination

Results will be published in peer-reviewed journals and presented at scientific meetings, without identifying participants, regardless of the direction of the findings, and will be updated in the trial registry. A summary of the results will be provided to participants and to the team of the outpatient clinic.

### Use of artificial intelligence tools

An AI-based large language model (Claude, Anthropic) was used to assist with language editing, organization of the manuscript according to journal and SPIRIT 2025 requirements, and verification of bibliographic references. All content was reviewed, edited, and approved by the authors, who take full responsibility for the accuracy of the manuscript. AI tools were not used to generate study data.

### Study status and timeline

The trial was registered in the Brazilian Registry of Clinical Trials (ReBEC; RBR-5wm9m42) on September 11, 2026. The present manuscript corresponds to protocol version 2 (December 2026), which incorporates the amendments listed in S2 Protocol. At the time of manuscript resubmission (December 2026), participant recruitment has not started, no participants have been enrolled, and no data have been collected. Recruitment is expected to begin in January 2027 and to be completed by December 2027. Data collection, including the 90-day follow-up assessments, is expected to be completed by June 2028. Data analysis and study results are anticipated by December 2028. No study results are available at the time of resubmission. The ethics-approved protocol is provided as S1 Protocol and the current protocol version as S2 Protocol. The statistical analysis plan is described in full in this article and in S2 Protocol; no separate statistical analysis plan document has been prepared. The items of the WHO Trial Registration Data Set are summarized in S1 Table.

## Discussion

This protocol describes a pilot, randomized, double-blind, sham-controlled trial of helmet-based tPBM in PLWH with cognitive impairment. Although non-invasive brain stimulation has been explored in HAND [13], we are not aware of any published controlled trial of tPBM in this population. The trial addresses a clinical need that ART alone has not resolved and tests an intervention whose proposed targets, namely mitochondrial function, glial activation, and synaptic plasticity, operate downstream of viral replication. The central question is whether the effects described in preclinical models translate into measurable cognitive change in humans. A negative result would also be informative, because it would help define the limits of this approach in HAND.

Cognitive outcomes will be assessed with a battery covering the domains most frequently affected in HAND rather than with screening instruments alone. Because cognitive impairment in PLWH is heterogeneous, domain-level assessment may detect effects that are restricted to specific functions, such as processing speed or executive control, and that brief global measures would miss. Repeated testing is subject to practice effects, and the sham-controlled design will allow these effects to be distinguished from those of the intervention.

Combining cognitive, inflammatory, neurotrophic, and genetic measures will allow examination of whether cognitive changes co-occur with changes in systemic inflammatory and neurotrophic markers, and whether common polymorphisms are associated with the magnitude of response. These analyses will describe associations and cannot establish mechanisms of action. Peripheral biomarkers are indirect indicators of central processes, and the genetic analyses are underpowered for definitive conclusions. Their value lies in generating hypotheses, for example on whether future trials should stratify participants by APOE ε4 status or by inflammatory profile. The 90-day follow-up will indicate whether any cognitive benefit persists after treatment ends, which will inform whether maintenance sessions should be tested in future studies.

As a pilot study, the trial will provide estimates of effect size and variability to inform the design and sample size of subsequent studies [24,25]. If the hypotheses are supported, the results would justify larger multicenter trials with longer follow-up, comparisons of dosimetric parameters, and the inclusion of neuroimaging or cerebrospinal fluid measures to examine central mechanisms more directly.

### Strengths and limitations

The main strengths of this trial are its randomized, sham-controlled design; the blinding of participants and outcome assessors; standardized, supervised treatment sessions with systematic adverse effect monitoring; a comprehensive neuropsychological assessment repeated at three time points; the inclusion of inflammatory, neurotrophic, and genetic measures; and a 90-day follow-up. The study also includes a clinically vulnerable population with high unmet need and limited therapeutic options.

Several limitations should be considered. As a pilot study without a formal sample size calculation, the trial may be underpowered to detect modest between-group differences, particularly in secondary and genetic analyses, and its results should be considered preliminary. Recruitment from a single referral center may limit generalizability to other populations and health care settings. Eligibility is based on a MoCA cutoff rather than on a formal diagnosis of HAND, so the sample may include individuals whose impairment is partly attributable to other factors. Repeated administration of the neuropsychological battery at short intervals may produce practice effects. Biomarkers will be measured in peripheral blood and will not directly reflect processes in the central nervous system, and no neuroimaging measures are included. Device operators will not be blinded, and the sham condition does not reproduce the mild scalp warming or the faint visible glow that may accompany active stimulation, which could compromise blinding; the integrity of blinding will not be formally assessed. Missing data will be handled by last observation carried forward, which may bias effect estimates. Finally, cognitive reserve [44], comorbid conditions, and psychosocial factors common in this population may contribute to variability in treatment response.

## Conclusion

This pilot trial will test whether helmet-based tPBM improves cognitive performance in PLWH with cognitive impairment compared with sham stimulation and whether any effect persists 90 days after treatment. By combining a comprehensive neuropsychological assessment with inflammatory, neurotrophic, and genetic measures, it will provide controlled data on the cognitive and biological correlates of tPBM in this population and help determine whether confirmatory trials of this non-pharmacological intervention are warranted.

## Data Availability

No datasets were generated or analysed during the current study. All relevant data from this study will be made available upon study completion.

## Acknowledgments

The authors thank the University of Pernambuco for its support and for providing the facilities for the biomarker analyses.

## Supporting information

**S1 Checklist. SPIRIT 2025 checklist.** Completed SPIRIT 2025 checklist of recommended items to address in a clinical trial protocol.

**S1 Protocol. Study protocol approved by the Research Ethics Committee (original language, Portuguese).**

**S2 Protocol. English translation of the study protocol, incorporating the amendments to be submitted to the Research Ethics Committee before recruitment.** The differences from S1 Protocol are listed at the end of the document.

**S1 Table. WHO Trial Registration Data Set.** Summary of the trial registration items for ReBEC RBR-5wm9m42.

**S1 Fig. Helmet-based transcranial photobiomodulation device (Head Up, Brazil).** (A) Helmet positioned on a mannequin head next to the control unit, which displays the stimulation frequency (40 Hz). (B) Inner surface of the helmet during operation, showing the light-emitting diode array and the faint visible red glow emitted by the device.

## Notes

### Competing Interest Statement

I have read the journal's policy and the authors of this manuscript have the following competing interests: D.C.M. receives research funding, equipment support, and honoraria from Head Up and serves as a member of its scientific advisory board. I.M.G.C. receives honoraria from Head Up. Head Up is the manufacturer of the transcranial photobiomodulation device used in this study and provides financial and equipment support for the research. All other authors declare no competing interests.

### Clinical Trial

RBR-5wm9m42

### Author Declarations

The study protocol was approved by the Research Ethics Committee of the HUOC/PROCAPE Hospital Complex, University of Pernambuco (Universidade de Pernambuco – UPE), Recife, Brazil, on April 1, 2026 (approval number: 8.328.504 CAAE: 95087626.5.0000.5192). Written informed consent will be obtained from all participants prior to enrollment and any study-related procedures. The study will be conducted in accordance with the Declaration of Helsinki and Brazilian National Health Council Resolution No. 466/2012. Participant recruitment has not yet commenced and is scheduled to begin in January 2027.

